# Lifestyle choices and low-grade inflammation among university students of Dhaka: A cross-sectional study

**DOI:** 10.64898/2026.12.22.26371133

**Authors:** Abdullah Al Maruf, Farhan Ahmed, A B M Alauddin Chowdhury, Mohammad Delwer Hossain Hawlader

**Affiliations:** Department of Public Health, North South University, Dhaka, Bangladesh; Department of Public Health, Daffodil International University, Dhaka, Bangladesh; NSU Global Health Institute (NGHI), North South University, Dhaka, Bangladesh

## Abstract

**Introduction:** Inflammation is a necessary defense mechanism of our immune system. But low-grade systemic inflammation over a long period of time contributes to chronic diseases such as cardiovascular diseases, cancer, type 2 diabetes etc. This cross-sectional study intended to explore the relationship between selected lifestyle, sociodemographic, and anthropometric factors and low-grade inflammation among university students.

**Methods:** The study was conducted by collecting blood samples to measure hs-CRP levels in 196 healthy students following convenience sampling. Baseline and sociodemographic characteristics, and anthropometric data were documented through a combination of validated and self-made, expert-reviewed questionnaire, height scales, and weight machines from January to February 2026. Stata 17 was utilized for descriptive statistics, bivariate tests, and logistic regression. In this study, blood test results showing 1-10 mg/L of hs-CRP have been deemed as reflecting the overall range of low-grade inflammation.

**Results:** The overall prevalence of low-grade inflammation (LGI) among university study participants was 37.2%. Female students in general especially at underweight and overweight BMI classes, young adults rather than teenagers, and students from lesser family income homes were observed to have higher mean LGI (hsCRP≥1). In the adjusted model, consuming two or more servings of fruits (AOR =0.22, 95% CI=0.08-0.65, p=0.006), and having at least one general well-being activity (AOR=0.44, 95% CI=0.19-0.98, p=0.045) were associated with lower odds of low-grade inflammation. Gym or home exercise regime turned out to have borderline association, weekly or monthly fasting showed a potential pattern and relaxation or stretching break in between study showed no statistically significant effect in reducing the odds of LGI.

**Conclusion:** Systemic low-grade inflammation among university students in urban Dhaka is primarily associated with lower fruit consumption and lack of general well-being activity, transition to adulthood, among other factors. Raising awareness at early ages, promoting daily fruit consumption, general well-being activity and anti-inflammatory lifestyle can potentially reduce the prevalence of LGI and the burden of non-communicable diseases, improve quality-of-life and increase health span.

## Introduction

Inflammation is a necessary defense mechanism of our immune system to fight off pathogens, neutralize toxins, repair damaged tissues, remove dead cells & debris and so on [1]. Different kinds of innate and adaptive cells of immune system, fibroblasts, and endothelial cells are involved during the process[2,3]. Besides, plethora of chemical mediators are also produced in the process which cause redness, heat, swelling, pain, and loss of function, the five classical signs of inflammation[2,3].

There are two main types of inflammation-Acute inflammation with a short-term rapid response (e.g. swelling and redness after a blow or getting cut) and Chronic inflammation with a long-term, low-grade activation (e.g. in cardiovascular diseases, diabetes, or arthritis) [4]. So, it is clear that inflammation can be a double-edged sword [5]. Despite the defensive role of inflammation to protect the body, excessive acute inflammation causes tissue damage (e.g. sepsis, allergic reactions) and chronic low-grade inflammation is significantly associated with diseases like Cancer, COPD, Type II Diabetes, Atherosclerosis, Alzheimer’s, and autoimmune diseases (e.g. rheumatoid arthritis, lupus) among others [2,6].

Inflammatory response is an interplay between genetics, environment and our lifestyles[7]. The study of our evolutionary past sheds light on how inflammation has come to play the role of double-edged sword in modern era. Our ancestors in paleolithic times used to be active hunting down animals and would succumb to injuries, snap ankles, suffer bruises frequently. So, inflammation to heal from the wounds would happen frequently as well in order to heal from the injuries quickly [8]. Therefore, it is no surprise that our bodies have developed robust immune response. But due to sedentary lifestyle, easy access to hospitals and fast foods, these strong inflammatory mechanisms are now responding to unhealthy lifestyle choices albeit in a subclinical level[8,9]. When this low-grade, subclinical inflammation happens for long enough time, it contributes significantly to the development of chronic diseases[10].

Inflammation is often compared to fire [5,11]. In controlled amount, fire keeps us warm, healthy and benefits us. But when the fire is too much or out of control, it can be destructive. But the fire does not need to be big to cause damage. It is now understood that low-grade chronic or on-going inflammation which is subclinical or below the level of pain, can contribute to development of NCDs aka chronic diseases [6,11]. The usual mechanism is: chronic LGI destroys healthy cells in organs, joints, arteries and other parts of the body and keeps the tissues from repairing [6,11]. Evidence also points out that LGI weakens epithelial barriers such as gut lining, lung epithelium, skin by disrupting tight junctions [12,13]. This induces oxidative stress and impairs the renewal process which makes tissues more permeable and vulnerable to pathogens, allergens, and toxins as seen in the case of atopic triads namely eczema, asthma and allergic rhinitis [13].

Low-grade inflammation is particularly associated with lifestyle factors [14]. Modern lifestyle has rapidly changed our dietary, sleeping, calorie burning and other patterns along with adding more stress. But our body is not evolved to deal with these rapid modern onslaughts [15,16]. In consequence, these unhealthy lifestyle factors cause cellular and metabolic stress leading to low-grade inflammation in response[17]. This pattern of ongoing, sub-clinical low-grade inflammation damages tissues if continued for a prolonged period of time ultimately contributing to chronic disease development [4].

Therefore, it is essential to know the pro-inflammatory and anti-inflammatory lifestyle factors. The research at hand is a cross-sectional study on university students to correlate whether some sociodemographic & anthropometric factors and lifestyle choices have pro-inflammatory association with ongoing, hidden low-grade inflammation or have anti-inflammatory association in helping to reduce inflammation. By adopting anti-inflammatory lifestyle choices, one can keep their inflammation within normal range and thus would be taking early action to reduce the chances of potential morbidity and mortality from non-communicable diseases (NCDs) [11].

There are several biomarkers that are used to detect inflammation. Among them, CRP has been one of the most important novel inflammatory markers since first discovered in 1930 by William S. Tillett and Thomas Francis Jr. at The Rockefeller Institute for Medical Research in New York [25,26]. Unlike Erythrocyte sedimentation rate (ESR), which reflects inflammation indirectly, CRP levels rise acutely and goes down promptly in response to triggers [27]. Discovered in the serum of a patient with acute pneumococcal pneumonia, this protein reacted with the C-polysaccharide of the pneumococcus cell wall, thus it was named C-reactive protein[25]. CRP is an acute phase protein produced by hepatocytes in liver in response to pro-inflammatory cytokines particularly Interleukin-6 and mostly used in cardiovascular risk prediction and to detect low-grade inflammation [26].

For our study to find prevalence of low-grade inflammation and its association with lifestyle factors among undergrad university students of Dhaka, we choose hs-CRP because of its ability to detect very low level of inflammation meaning it’s highly sensitive[28,29]. Other C-reactive protein tests are not fitting for our research study. For example, qualitative CRP only gives ranges and quantitative standard CRP can’t usually detect very low-grade inflammation level despite their cost-effectiveness [30].

This cross-sectional study was done to investigate the prevalence of low-grade inflammation (LGI) and its possible association with some lifestyle, sociodemographic & anthropometric factors among university students by using hs-CRP as biomarker of choice in order to fill the gap of such kind of study in Bangladesh. The factors considered for the study are age, gender, residence, and financial condition of the family as sociodemographic variables, BMI as anthropometric variable, and diet, exercise regime, sleeping pattern, fasting pattern, general well-being activity and stretching break during study as lifestyle variables. The result of our investigation has been presented in this paper. This study aims to contribute to raising awareness with regard to the high-grade challenge low-grade inflammation poses [10].

## Materials and Methods

### Study design

A cross-sectional study was conducted. Target population of this study was the undergraduate students of Daffodil International University, Dhaka. Study site was the campus of Daffodil International University (DIU). Phlebotomists from Generic Healthcare Ltd., Adabor, Dhaka, a RIQAS certified diagnostic lab, drew 2 mL of blood from participants through venal puncture. Their Diagnostic Lab performed hs-CRP test using Fluorescence Immunoassay (FIA) method. After 7 days, blood was discarded appropriately. At the same time, volunteers from DIU helped record weight and height using weight machine and height scale to calculate BMI. Students answered the questionnaire before providing blood sample.

### Study period, sample size, inclusion & exclusion criteria

The study was conducted between January 2026 and February 2026. While research has been done to examine chronic subclinical inflammation in middle aged Bangladeshi population [31], studies to uncover specific associated factors and low-grade inflammation state among university students of Bangladesh remain limited. After reviewing existing literature, the sample size was computed with 15% expected prevalence [32], 95% confidence interval (CI) and 5% margin of error. The final sample size was calculated to be **196** participants. All participants were consenting adult (above 18 years of age), healthy students of DIU. Efforts were made to ensure that students with any recent accident, injury, infection, common cold, known autoimmune and chronic diseases were not included in this study.

### Sampling & data collection

Convenient sampling technique was applied for this study. Sizeable number of undergrad students were collected from Public Health Department and sizeable numbers were also collected from several other departments to allow for diversity in lifestyle choices. After verifying patient identification, blood was collected by performing venipuncture using sterile technique into a plain or SST (serum separator tube) tube. The tube was labeled with patient ID, date, and time. BMI was measured by taking weight and height of the student by using weight and height scales respectively and then calculating it by using the formula: weight (kg)/height^2^ (m^2^) after converting the centimeter height into meter. A self-made, semi-structured questionnaire reviewed by public health experts and pre-tested among students was used to collect sociodemographic and lifestyle information for this study. The questionnaire also included two (2) relevant questions from the STC-8 tool (Starting the Conversation-8) to measure participants’ eating habit over the past 30-days period counting from the survey date.

### Data analyses

After collecting the lifestyle questionnaire, responses were entered into MS Excel in coded form. Then they were imported to Stata. They were cleaned and analyzed using Stata MP 17. The codes for the data analysis are available from https://doi.org/10.5281/zenodo.25408554. Analyses for each lifestyle factor were performed using all available responses, resulting in slight variations in sample size across specific variables. Continuous variables were summarized using mean and standard deviation. Categorical variables were summarized using frequency and percentages. For hs-CRP values, median and IQR (Interquartile range) have also been shown in addition to mean and standard deviation. The association between age of students as categorical variable and low-grade inflammation was tested using Fisher’s exact test due to low cell count in some cells. The association between other categorical variables and low-grade inflammation was tested through chi-square test of independence. p value of less than 0.05 was considered significant. Binary logistic regression was used to calculate the crude odds ratios (CORs) and the corresponding 95% confidence intervals (95% CIs) to analyze the associations between low-grade inflammation and sociodemographic characteristics, lifestyle factors. Multiple logistic regression was performed to calculate adjusted odds ratio (AORs) to adjust for confounders such as age, BMI, and gender. All tests were two-sided, and p<0.05 was regarded as statistically significant.

### hs-CRP test methodology

The test is based on the Fluorescence Immunoassay (FIA) principle. C-reactive protein present in the patient sample binds with fluorescent labeled and CRP antibodies in the test cartridge to form an antigen antibody complex. The analyzer detects the fluorescence intensity, which is proportional to the concentration of hs-CRP in the sample. The result is automatically calculated and expressed in mg/L. The detailed methodology is available from the following link:

https://dx.doi.org/10.17504/protocols.io.epv567bydg1b/v1. From clinical standpoint, **1-3 mg/L** of hs-CRP in blood test is usually considered to be an indication of possible low-grade inflammation and **3-10 mg/L** to be more elevated level of low-grade inflammation [27,33,34]. In this research, **1-10 mg/L** of hs-CRP has been deemed as covering the whole range of low-grade inflammation. Hs-CRP level below 1 mg/L has been deemed normal and we didn’t have any case of >10 mg/L in our research which would indicate significant infection [27,33].

### Ethics

Ethical clearance was obtained from the Institutional Review Board of North South University (2025/OR-NSU/IRB/1002). Each participant was briefed about the study’s objectives before data collection. The privacy and anonymity of the participants were ensured and informed consent was obtained. Participation in this study was voluntary and participants could withdraw from the study at any moment. Confidentiality of the information given by the participants were preserved.

## Results

### (a) Descriptive Results

A total of 196 undergrad students participated in this study. The characteristics of the study participants are detailed in Table 1. The mean age of the participants was 21.2 years (standard deviation [SD] 1.28). Female and male participants were represented almost equally (51.5% female and 48.5% male). Among the participants, 40.6% female and 33.7% male had low-grade inflammation.

**Table 1:** Sociodemographic, anthropometric, biochemical, and lifestyle characteristics of Participants (*N* = 196*)

| **Variable** | **Category/Mean ± SD** | ***n* (%)** |
|---|---|---|
| **Age (in years)** | 21.2 ± 1.28 |  |
| **Gender** | Male | 95 (48.5) |
|  | Female | 101 (51.5) |
| **Monthly Family Income** | Less than 50,000 Taka (BDT) | 81 (41.3) |
|  | 50,000 -100,000 Taka (BDT) | 78 (39.8) |
|  | 100,001-150,000 Taka (BDT) | 19 (9.7) |
|  | 150,001-200,000 Taka (BDT) | 9 (4.6) |
|  | More than 200,000 Taka (BDT) | 9 (4.6) |
| **Body Mass Index (BMI)** | 23.3 ± 4.15 |  |
|  | Underweight (<18.5) | 21 (10.7) |
|  | Normal weight (18.5-22.9) | 78 (39.8) |
|  | Overweight at risk (23-24.9) | 36 (18.4) |
|  | Obese I (25-29.9) | 49 (25.0) |
|  | Obese II (≥30) | 12 (6.1) |
| **CRP level** (measured through High sensitivity C-reactive protein or **hs-CRP in mg/L**) | 1.1 ± 0.96 |  |
|  | Normal (0-0.9) | 123 (62.8) |
|  | Low-grade Inflammation (1-3) | 62 (31.6) |
|  | Higher LGI (>3) | 11 (5.6) |
| **Residence** | Hall residents | 48 (24.5) |
|  | Non-hall residents | 148 (75.5) |
| **Fast food eaten per week** | 0-1 | 60 (31.4) |
|  | 2-3 | 95 (49.7) |
|  | 4 or more | 36 (18.9) |
| **Fruits consumed per day** | 0 serving<br>1 serving<br>2 or more servings | 73 (38.0)<br>88 (45.8)<br>31 (16.2) |
| **Use of medication** | Yes<br>No | 32 (17)<br>156 (83) |
| **Siesta/Midday nap** | Yes<br>No<br>Only when feeling tired | 39 (20.4)<br>51 (26.7)<br>101 (52.9) |
| **Fasting pattern** | Do not Fast weekly/monthly<br>Fast weekly/monthly | 180 (91.8)<br>16 (8.2) |
| **General Well-being activity** | Yes<br>No | 45 (26.5)<br>125 (73.5) |
| **Exercise regime** | Gym/Home exercise<br>None | 26 (14.8)<br>150 (85.2) |
| **Relaxation/Stretching break during study** | No/Did not pay attention<br>≤30/60 minutes | 87 (55.4)<br>70 (44.6) |

\**Sample sizes vary across some variables due to missing responses. Missing responses: Fast food eaten per week (n=5), fruits consumed per day (n=4), use of medication (n=8), siesta/midday nap (n=5), general well-being activity (n=26), exercise regime (n=20) and relaxation/stretching break during study (n=39).”*

Mean BMI of participants was 23.3 (SD ± 4.15) (Table 1). 39.8% students were in normal weight range, 10.7% were underweight, 18.4% were overweight and the remaining 31.1% were in different obesity categories. Mean hs-CRP was 1.1 (SD ± 0.96). 62.8% students had hs-CRP value of 0-0.9 mg/L (normal), 31.6% students had hs-CRP value of 1-3 mg/L (possible low-grade inflammation). 5.6% students had above 3 mg/L (higher level of low-grade inflammation). Overall prevalence of Low-grade inflammation was 73/196 = 37.2%.

#### Distribution and profile of Inflammatory Biomarker (hs-CRP)

In our study, 25^th^ percentile of hs-CRP is at 0.6 mg/L and 75^th^ percentile is at 1.2 mg/L, giving an IQR of 0.6 mg/L. Mean (1.1 mg/) exceeds the median (0.8mg/L) and from 1.6 mg/L up to 5.7 mg/L, the percentages of participants hover around 1%. So, there is an overall skewness to the distribution of hs-CRP values among participants as seen in Fig 2.

**Fig 1:**
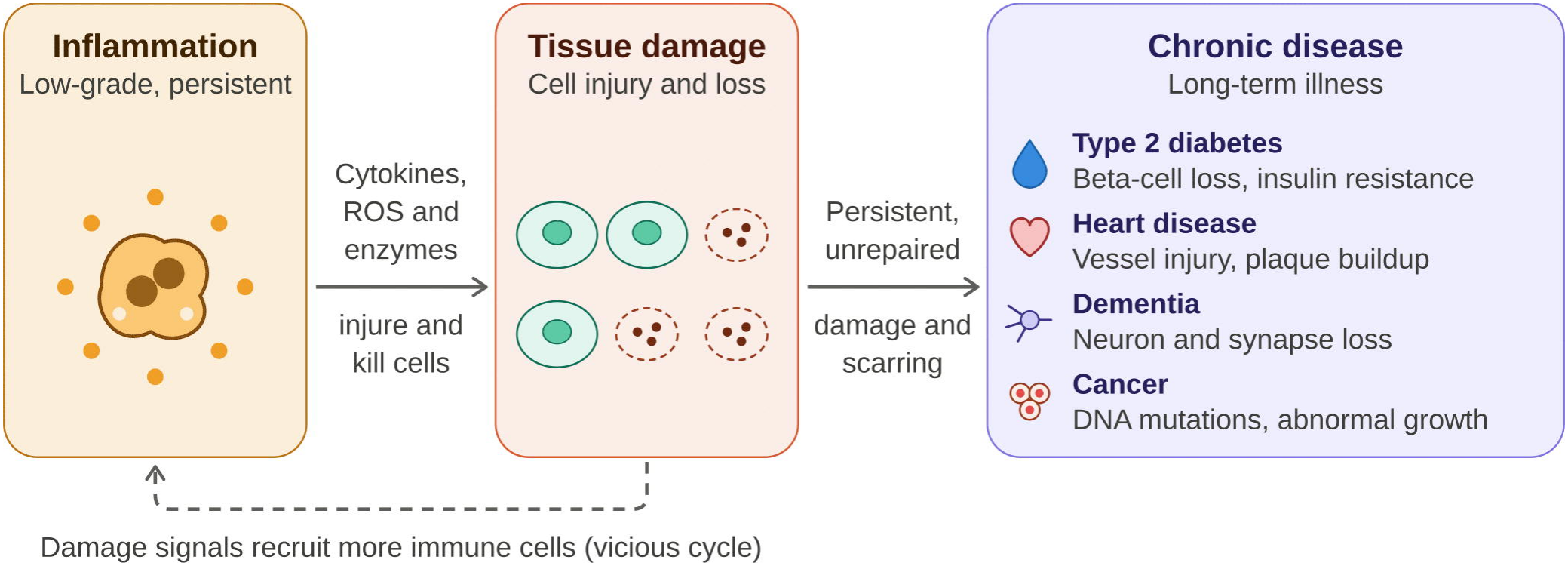
Low-grade inflammation → Tissue Damage → Chronic disease [4,18–24]

**Fig 2:**
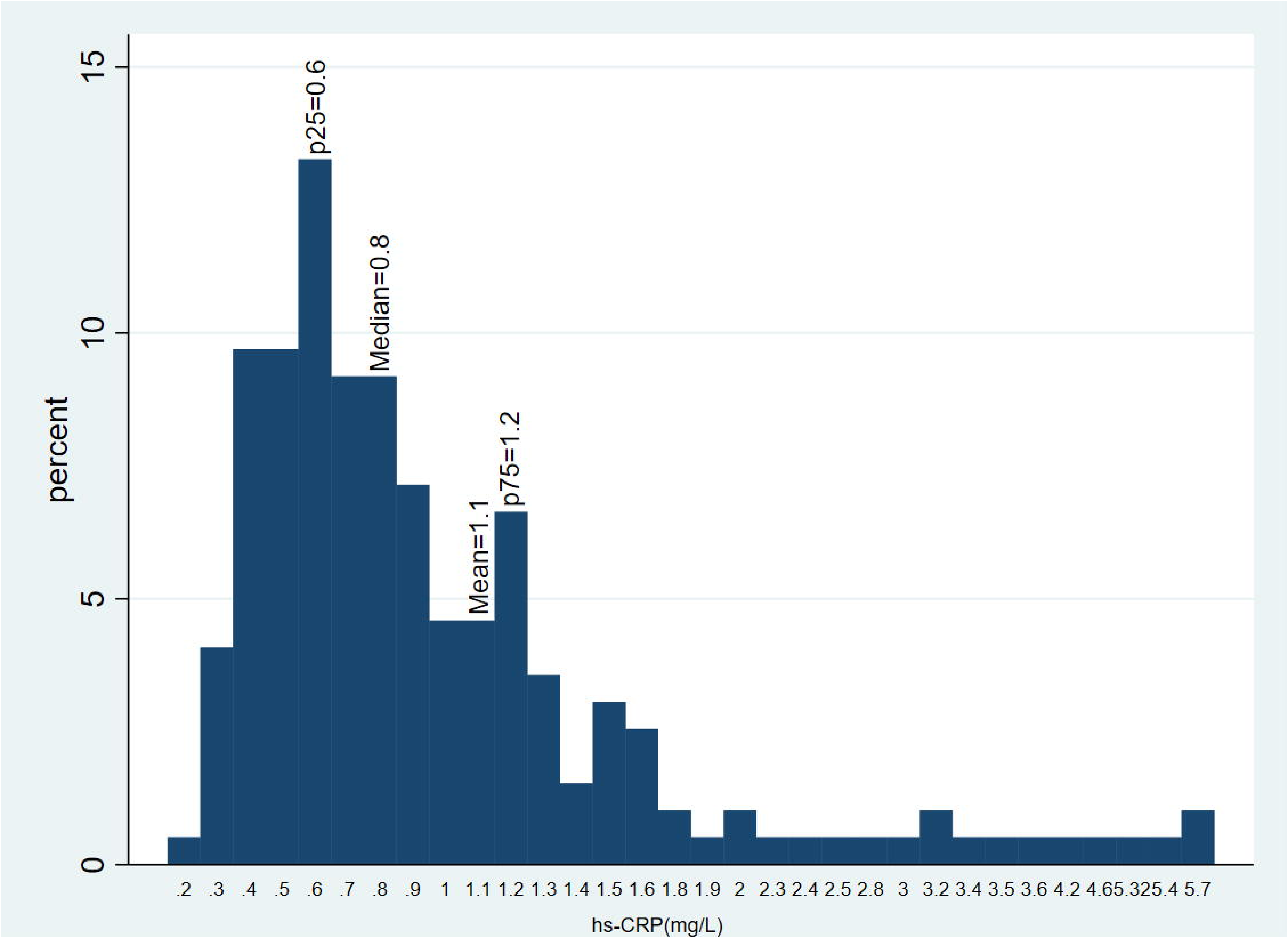
Percentages of different levels of High sensitivity CRP (mg/L) test results

The mean hs-CRP appears to be higher in males in normal weight class of our sample as seen in Fig 3. In underweight, overweight, and obese categories, females have higher mean hs-CRP than males. So, the graph suggests a trend toward higher level of low-grade inflammation among females with poor weight management compared to males. However, statistical testing is required to determine if this difference is significant.

**Fig 3:**
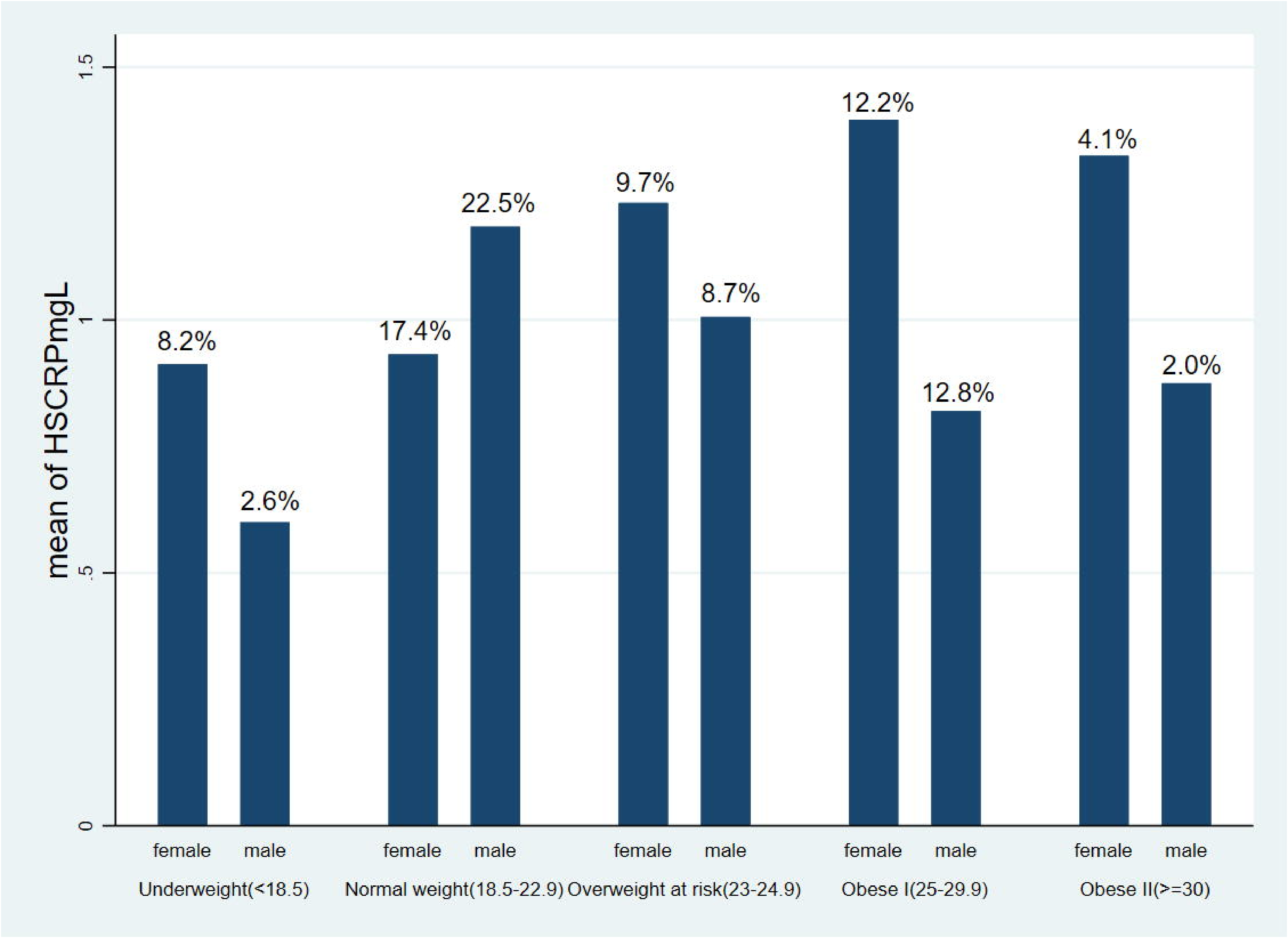
Mean hs-CRP among males and females of different BMI categories

### (b) Inferential Results

Association between low-grade inflammation and different sociodemographic & lifestyle factors through bivariate analyses are presented in Table 2. To assess the relationship between age and low-grade inflammation (LGI), a Fisher’s exact test was performed which showed a significant association (p=0.025). Across age groups, the proportion of participants with LGI fluctuated, ranging from 7.7% at age 19 to 47.9% and 50.0% at ages 20 and 22, and approximately 30% at ages 21 and 23. Categories at the extremes (ages 18, 24, and 25) had sparse cell counts (n ≤ 4), precluding reliable subgroup comparison.

**Table 2:** Bivariate associations between Low-grade Inflammation and Sociodemographic & Lifestyle variables (*N* = 196*)

| Characteristic | Normal,<br>n (row %) | Low-grade Inflammation, n (row %) | Total, n (%) | Test Statistic | P value |
|---|---|---|---|---|---|
| **Age**<br>18 | 1 (50) | 1 (50) | 2 | Fisher’s exact =0.025 | **0.025** |
| 19 | 12 (92.3) | 1 (7.7) | 13 |  |  |
| 20 | 25 (52.1) | 23 (47.9) | 48 |  |  |
| 21 | 45 (70.3) | 19 (29.7) | 64 |  |  |
| 22 | 17 (50.0) | 17 (50.0) | 34 |  |  |
| 23 | 21 (70.0) | 9 (30.0) | 30 |  |  |
| 24 | 2 (50.0) | 2 (50.0) | 4 |  |  |
| 25 | 0 (0.0) | 1 (100.0) | 1 |  |  |
| Total | 123 (62.8) | 73 (37.2) | 196 (100) |  |  |
| **Fruit servings per day**<br>0 serving | 40 (54.8) | 33 (45.2) | 73 | Pearson*χ*<sup>2</sup>(2, N=192) =6.27 | **0.044** |
| 1 serving | 56 (63.6) | 32 (36.4) | 88 |  |  |
| 2 servings or more | 25 (80.7) | 6 (19.3) | 31 |  |  |
| Total | 121 (63.0) | 71 (37.0) | 192 (100) |  |  |
| **General Well-being activity**<br>None | 72 (57.6) | 53 (42.4) | 125 | Pearson*χ*<sup>2</sup>(1, N=170) =4.54 | **0.033** |
| Yes | 34 (75.6) | 11 (24.4) | 45 |  |  |
| Total | 106 (62.4) | 64 (37.6) | 170 (100) |  |  |
| **Fasting pattern**<br>Do not fast weekly/monthly | 110 (61.1) | 70 (38.9) | 180 | Pearson*χ*<sup>2</sup>(1, N=196) =2.55 | 0.110 |
| Fast weekly/monthly | 13 (81.3) | 3 (18.8) | 16 |  |  |
| Total | 123 (62.8) | 73 (37.2) | 196(100) |  |  |
| **Exercise regime**<br>None | 89 (59.3) | 61 (40.7) | 150 | Pearson*χ*<sup>2</sup>(1, N=176) =2.90 | 0.088 |
| Gym/Home | 20 (76.9) | 6 (23.1) | 26 |  |  |
| Total | 109 (61.9) | 67 (38.1) | 176 (100) |  |  |
| **Relax/Stretch Break**<br>No/don’t pay attention | 51 (58.6) | 36 (41.4) | 87 | Pearson*χ*<sup>2</sup>(1, N=157) =1.65 | 0.199 |
| ≤30/60 min | 48 (68.6) | 22 (31.4) | 70 |  |  |
| Total | 99 (63.1) | 58 (36.9) | 157(100) |  |  |

*Note: Percentages are row percentages calculated based on available data within each category. Total sample size varies across variables due to item non-response (n = 192 for daily fruit consumption; n = 170 for general well-being activity; n = 176 for exercise regime; n = 157 for relax/stretch breaks). Fisher’s exact test was applied for age due to sparse cell counts (n ≤ 4); Pearson’s Chi-square tests were formed for all other variables. Bold p-values denote statistical significance at p<0.05. All tests are two-sided at 95% CI.*

A Chi-square test indicated a significant association between daily fruit intake and low-grade inflammation (χ^2 =6.27, p=0.044). Moreover, the prevalence of LGI was lowest among participants consuming two or more servings per day (19.3%), compared to those consuming one serving (36.4%), and zero servings (45.2%).

Furthermore, Chi-square test revealed a significant association between participation in general well-being activities and low-grade inflammation (χ^2 =4.54, p=0.033). Specifically, the prevalence of LGI was substantially lower among individuals engaging in well-being activities (24.4%) compared to those reporting none (42.4%).

Additionally, bivariate associations for fasting pattern, physical activity habits, study breaks for relaxation/stretching and LGI status showed neither fasting pattern (χ^2=2.55, p = 0.110), exercise regime (χ^2=2.90, p = 0.088), nor study breaks for relaxation/stretching (χ^2=1.65, p = 0.199) demonstrated statistically significant associations with LGI. However, LGI prevalence was lower among participants reporting a weekly/monthly fasting pattern (18.8%) relative to those with none (38.9%), those with a gym or home exercise routine (23.1%) relative to those with none (40.7%), and among those who observed relaxation/stretching breaks (31.4%) compared to those who did not (41.4%).

Bivariate and multivariable logistic regression analyses were conducted to evaluate factors associated with LGI (Table 3). Given the exploratory nature of the study, separate multivariable models were fitted for daily fruit consumption and general well-being activities, each adjusted for potential confounding by age, BMI, and gender. Both crude odds ratios (COR) and adjusted odds ratios (AOR) with corresponding 95% confidence intervals (CI) and model diagnostics are summarized below.

**Table 3:**
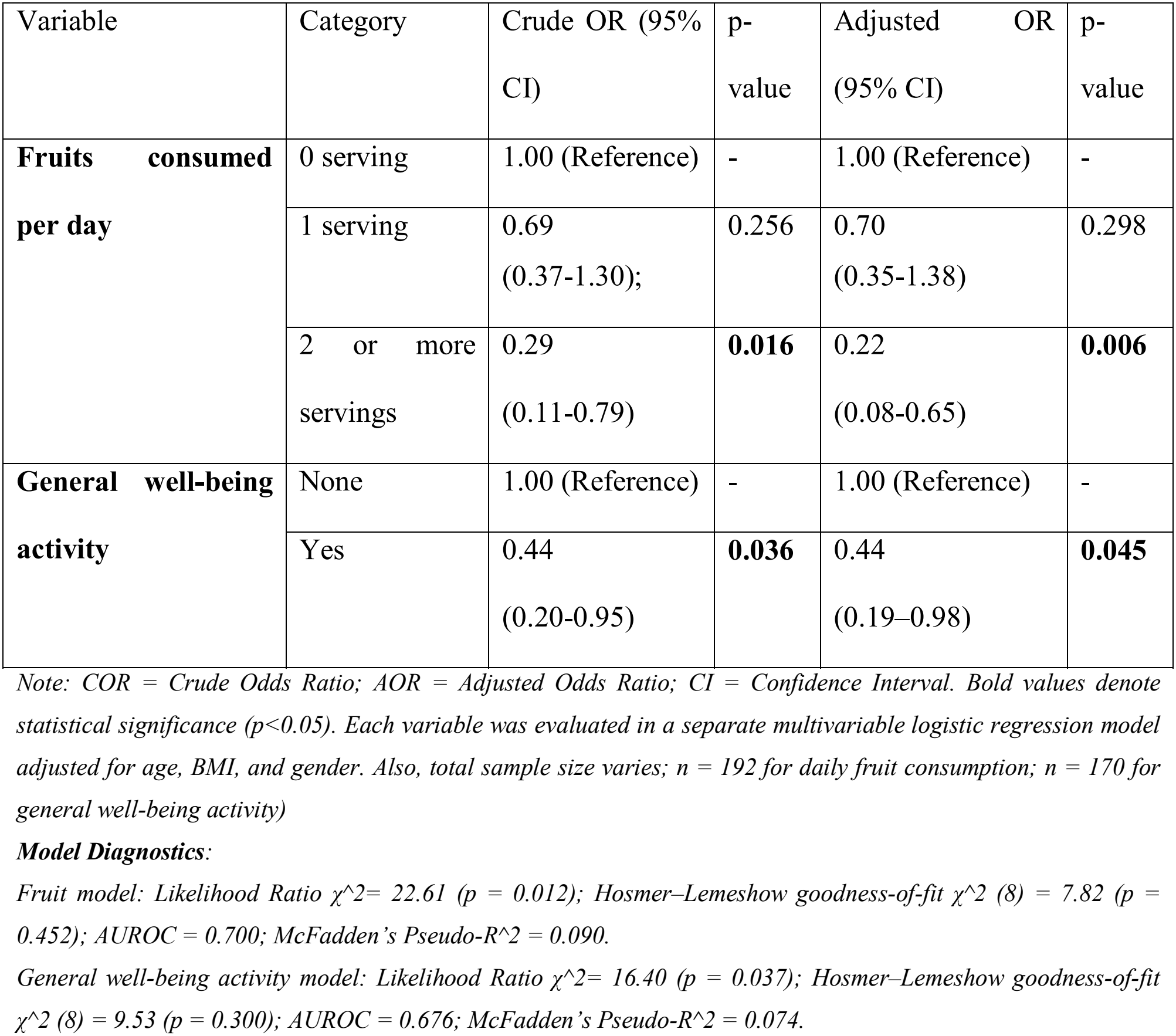
Bivariate & Multivariate Logistic Regression analysis of factors associated with Low-grade inflammation (*N* = 196*) **Outcome:** Low-grade inflammation (No/Yes)

| Variable | Category | Crude OR (95% CI) | p-value | Adjusted OR (95% CI) | p-value |
|---|---|---|---|---|---|
| **Fruits consumed per day** | 0 serving | 1.00 (Reference) | - | 1.00 (Reference) | - |
|  | 1 serving | 0.69<br>(0.37-1.30); | 0.256 | 0.70<br>(0.35-1.38) | 0.298 |
|  | 2 or more servings | 0.29<br>(0.11-0.79) | **0.016** | 0.22<br>(0.08-0.65) | **0.006** |
| **General well-being activity** | None | 1.00 (Reference) | - | 1.00 (Reference) | - |
|  | Yes | 0.44<br>(0.20-0.95) | **0.036** | 0.44<br>(0.19–0.98) | **0.045** |

*Note: COR = Crude Odds Ratio; AOR = Adjusted Odds Ratio; CI = Confidence Interval. Bold values denote statistical significance (p<0.05). Each variable was evaluated in a separate multivariable logistic regression model adjusted for age, BMI, and gender. Also, total sample size varies; n = 192 for daily fruit consumption; n = 170 for general well-being activity)*
***Model Diagnostics**:*
*Fruit model: Likelihood Ratio χ^2= 22.61 (p = 0.012); Hosmer–Lemeshow goodness-of-fit χ^2 (8) = 7.82 (p = 0.452); AUROC = 0.700; McFadden’s Pseudo-R^2 = 0.090.*
*General well-being activity model: Likelihood Ratio χ^2= 16.40 (p = 0.037); Hosmer–Lemeshow goodness-of-fit χ^2 (8) = 9.53 (p = 0.300); AUROC = 0.676; McFadden’s Pseudo-R^2 = 0.074.*

#### Fruit consumption model

Compared to non-consumers, participants consuming one fruit serving per day showed no statistically significant reduction in the odds of low-grade inflammation in either unadjusted with (COR=0.69, 95% CI: 0.37-1.30, p=0.256) or when adjusted for age, BMI, and gender, the (AOR =0.70, 95% CI: 0.35-1.38, p=0.298). However, consuming two or more servings of fruit per day was significantly associated with lower odds of LGI in both unadjusted (COR=0.29, 95% CI=0.11-0.79, p=**0.016)** and adjusted analyses (AOR=0.22, 95% CI=0.08-0.65, p=**0.006**) representing a 78% reduction in adjusted odds. The adjusted model demonstrated an acceptable overall fit as indicated by the likelihood ratio test (χ^2^ = 22.61, p = 0.012) in addition to reasonable discriminative ability (AUROC = 0.70), and modest explanatory power (McFadden’s pseudo-R^2^ = 0.090). The Hosmer-Lemeshow goodness-of-fit test was non-significant (χ^2^ = 7.82, p = 0.452), confirming that the model’s predictions did not significantly deviate from the observed data.

#### General well-being activity model

Compared to those who reported not participating in any general well-being activity, those who participated in at least one activity such as rooftop gardening or any other mood-enhancing activity had 56% lower odds of having LGI (COR= 0.44, 95% CI=0.20-0.9, p = **0.036**). This relationship persisted after adjusting for age, BMI, and gender (AOR= 0.44, 95% CI=0.19-0.98, p = **0.045**). Furthermore, the model exhibited a statistically significant fit, as indicated by the likelihood ratio test (χ^2^ = 16.40, p = 0.037); The Hosmer-Lemeshow goodness-of-fit test was non-significant (χ^2^ = 9.53, p = 0.300), confirming that the model’s predictions did not significantly deviate from the observed data. However, the model’s overall explanatory and discriminative powers were modest. McFadden’s pseudo-R^2^ was 0.074, suggesting that the included covariates accounted for a small proportion of the variance in the outcome (respondents having LGI), with an area under the receiver operating characteristic curve (AUROC) of 0.676.

## Discussion

The study explored the prevalence of LGI and its potential relation to sociodemographic, lifestyle, and anthropometric factors among university-going urban-living adults in the context of Bangladesh.

The planned expected prevalence was estimated based on a study in which moderately high values of hs-CRP (1-3 mg/L) were found in 14.1% of women and 22.7% of men respectively [32]. Based on an expected prevalence of 15% and a 5% margin of error at a 95% confidence interval, the minimum required sample size was calculated as 196. In the final sample (n=196), the observed prevalence was 37.2% (95% CI: 30.5% -44.0%) which was significantly higher than the anticipated planning value (one proportion z-test, z = 8.72, p<0.001). Because the observed prevalence was higher than assumed a priori, the achieved margin of error for the prevalence estimate was ±6.77% (margin of error = standard error X 1.96 = 0.03453 X 1.96 = 0.0677)

In our study, more female students had low-grade inflammation than males and the sample characteristic shows a trend where females at non-normal BMI ranges such as in underweight and obesity classes tend to have much higher mean hs-CRP level compared to males. That might partly explain the higher prevalence of LGI among females. Mean hs-CRP 1.1 mg/L makes sense considering the prevalence of LGI. Majority students were in normal inflammation range and a small percentage came up having higher level of LGI.

At age 19, relatively small percentage (7.7%) of students have low-grade inflammation whereas above that age, substantial percentages (ranging between 29.7% and 50%) have LGI at each age category having enough participants. This jump in elevated hs-CRP level starting at 20 years age could indicate that at age 19, students are still adolescents and as such have some innate protection against lifestyle related inflammation as a perk of younger age while age 20 could indicate a shift to higher vulnerability to ongoing, but silent low-grade systemic inflammation. In previous studies, this age-related jump in inflammation known as inflammaging is well known in general population [15,35].

Those who took two or more servings of fruit per day were shown to have significantly lower odds of systemic inflammation (78% lower odds after adjustment, p= **0.006**). A possible explanation could be that consumption of fruits imparts a healthy influence on the immune system due to the richness of phytochemicals found in fruits as described in the anti-inflammatory lifestyle guideline [11]. Although, our logistic regression model achieved an adequate statistical fit and an acceptable capacity to discriminate between participants with LGI and no LGI, the modest explanatory power underscores the highly complex, multifactorial etiology of sub-clinical inflammation in apparently healthy people.

Having a regular general well-being activity such as rooftop gardening, or a relaxation routine such as aromatherapy or hobby as a form of de-stressing activity was associated with lower odds of systemic inflammation in a statistically significant manner (56% lower odds after adjustment, p=**0.045**). This helps the body to respond to stressors in a healthy way. Although our logistic regression model achieved an adequate statistical fit, its overall predictive capacity was limited. This suggests that while the identified risk factors are significantly associated with low-grade inflammation, they capture only a fraction of its clinical variance.

Overall, these patterns of observed associations are unsurprising given the highly complex, systemic, and multifactorial etiology of low-grade inflammation, which is heavily influenced by unmeasured lifestyle, genetic, and environmental confounders[36].

In the present study, other lifestyle behaviors including intermittent fasting patterns regular exercise routines, and study breaks for stretching or relaxation did not show statistically significant associations with LGI. Although physical activity and stress-reduction breaks are well-documented anti-inflammatory modalities in broader clinical literature [11], our cross-sectional sample size and crude categorical measures may have lacked statistical power to detect modest associations. Future prospective investigations with granular, objective assessments of physical activity duration and dietary timing are warranted to clarify these relationships in young adults.

In the study’s young urban sample, only a small proportion (5.6%) of participants exhibited hs-CRP concentrations exceeding the clinical high-cardiovascular-risk threshold of (>3 mg/L) [32]. This is expected since university students do not have a long history of unhealthy lifestyle compared to general populace who do have a higher percentage of people represented in the higher LGI range as evidenced from findings in previous studies [37,38].

Exploratory subgroup profiles also suggested variations across demographic and anthropometric strata (Figure 3 and 4). Descriptively higher mean hs-CRP concentrations were noted among females in the underweight and obese categories, as well as among participants from lower household income brackets. However, no formal hypothesis testing was performed for these subgroups. These observations should therefore be interpreted cautiously and evaluated further in adequately powered multivariable analyses.

The study has several limitations. Firstly, the cross-sectional design precludes causal inferences regarding the relationship between lifestyle behaviors and systemic inflammation, as temporality cannot be established. Secondly, the sample was drawn exclusively from a single private university in Dhaka via non-probability sampling, which restricts the generalizability of these findings to broader young adult populations across urban Bangladesh. Thirdly, lifestyle factors, physical activity, and dietary habits were evaluated through self-administered questionnaires for the most part, which are inherently susceptible to recall inaccuracies and social desirability bias. Fourthly, inflammation status was ascertained using a single cross-sectional measurement of hs-CRP, hence lacking the scope to evaluate and provide a more comprehensive characterization of chronic systemic inflammation. Fifthly, missing data were present across several self-reported lifestyle variables, which reduced the effective analytical sample for complete-case analyses and may have introduced non-response bias. Finally, instead of a single biomarker, composite scores based on multiple biomarkers could potentially portray a better picture of the inflammation level [39,40].

Based on the findings from the study, following recommendations are being proposed for evaluation: Promotion of increasing awareness of silent, sub-clinical nature of low-grade systemic inflammation among university students paying special attention to those in early adulthood. Also, priority should be given to disseminating articles and pamphlets highlighting the risk of pro-inflammatory lifestyle and promoting the benefits of anti-inflammatory lifestyle in university canteen area and elsewhere besides designing interventions for effective lifestyle modification. In addition, steps can be taken to have a dedicated ‘fruit-court’ on campus, where prices can be subsidized by authority so students can buy from a diverse collection at a cheaper price or fruits can be included free of cost with meal purchase. Also, conducting a longitudinal, cohort study among general population to identify causal relationships would be crucial to refining & improving interventions. Lastly, but not least, government policy to combat inflammation preferably at an early age could go a long way in reducing the burden of chronic diseases.

## Conclusion

This study highlights that low-grade inflammation, measured through hs-CRP is already present among undergraduate students in their early adulthood. The occurrence is shaped by a combination of fruit intake habit, well-being activity pattern, body weight status and socioeconomic background, underscoring the need for early, preventive intervention before inflammatory burden accumulates into chronic diseases.

## Data Availability

All data produced are available online at:
1. https://dx.doi.org/10.17504/protocols.io.epv567bydg1b/v1
2. https://doi.org/10.5281/zenodo.25408554

## Acknowledgment

We also acknowledge the contributions of Jharine Jahan Boishakhi and Md. Shoabur Rahman during the data collection process.

